# Retrospective Investigation of the Clinical Efficacy and Safety of Mirogabalin for Subacute or Chronic Cough

**DOI:** 10.64898/2026.12.08.26367791

**Authors:** Tomomi Ichikawa, Hirokazu Taniguchi

## Abstract

**Background:** Cough hypersensitivity syndrome underlies both refractory chronic cough (RCC) and unexplained chronic cough (UCC). Although conventional gabapentinoids modulate neuronal cough reflex sensitivity, their clinical utility is frequently limited by central nervous system adverse events. Mirogabalin is a potent, selective α_2_δ ligand with superior receptor-binding characteristics and favorable tolerability. This study aimed to retrospectively evaluate the clinical efficacy, safety, and predictive factors associated with mirogabalin treatment for subacute or chronic cough.

**Methods:** We retrospectively analyzed 57 adult patients (median age 62 years, 35 females) who were newly prescribed mirogabalin for subacute or chronic cough (duration ≥ 4 weeks) at Toyama Prefectural Central Hospital between April 2019 and June 2023. Clinical response was classified as Marked (almost complete resolution or marked improvement), Limited (partial improvement), or Null (no change or worsening). Patient demographics, clinical diagnoses, physiological and laboratory findings, previous medication histories, and adverse events were evaluated across response groups.

**Results:** A Marked response was achieved in 26 patients (45.6%), a Limited response in 10 (17.5%), and a Null response in 21 (36.8%). Marked response rates exceeded 50% in post-infectious cough (70.0%, 7/10), UCC (54.5%, 12/22), and cough hyperreactivity (50.0%, 4/8). Shorter cough duration (<1 year: 55.0% Marked vs. >3 years: 21.4% Marked; *p* = 0.0318) and lower baseline peripheral blood neutrophil count (median 3,669/μL in Marked vs. 4,635/μL in Null; *p* < 0.001) were significantly associated with a Marked response. Resistance to prior H_1_-antihistamines (*p* = 0.0377) and leukotriene receptor antagonists (LTRA; *p* = 0.0197) was significantly associated with a favorable response to mirogabalin. Adverse events occurred in 6 patients (10.5%; somnolence *n* = 4, foot paresthesia *n* = 1, increased appetite *n* = 1) with no serious adverse events, and all resolved following drug discontinuation.

**Conclusions:** These preliminary findings suggest the potential clinical utility and favorable tolerability of mirogabalin for refractory subacute or chronic cough, with shorter cough duration and lower baseline neutrophil counts serving as candidate predictors of response. Larger prospective studies incorporating objective cough assessments are warranted.

## Introduction

Cough is a common respiratory symptom, classified by duration into three categories: acute cough (<3 weeks), subacute cough (3–8 weeks), and chronic cough (≥ 8 weeks). Chronic cough affects approximately 10% of the adult population globally [1-3] and imposes a substantial disease burden, including impaired health-related quality of life, reduced work productivity, and considerable healthcare utilization [4,5]. The clinical management of chronic cough is fundamentally based on identifying and treating underlying etiologies, often confirmed through therapeutic trials with inhaled corticosteroids (ICS), bronchodilators, or proton pump inhibitors [6,7]. However, a substantial proportion of patients fail to respond adequately to standard treatments, presenting as either refractory chronic cough (RCC), where cough persists despite guideline-directed therapy for identified conditions, or unexplained chronic cough (UCC), where no underlying etiology is identified.

Recent advances indicate that “cough hypersensitivity syndrome” (CHS), characterized by pathological neuronal hypersensitivity within vagal sensory pathways, serves as the shared neurobiological substrate for both RCC and UCC [8]. Consequently, centrally acting neuromodulators targeting cough reflex hypersensitivity have emerged as a promising therapeutic strategy. Gabapentinoids, which bind to the α_2_δ subunit of voltage-gated calcium channels (VGCCs) to suppress excitatory neurotransmitter release, have demonstrated clinical efficacy in refractory cough [8-11]. However, conventional gabapentinoids—such as gabapentin and pregabalin—are frequently associated with central nervous system adverse events, including somnolence, dizziness, and cognitive dysfunction, leading to high discontinuation rates in clinical practice.

Mirogabalin is a novel, potent, and highly selective α_2_δ ligand approved in Japan in 2019 for neuropathic pain [12-14]. It exhibits a slower receptor dissociation rate for the α_2_δ-1 and α_2_δ-2 subunits, resulting in potent and sustained analgesic effects with superior bioavailability and a lower incidence of central adverse events compared with earlier gabapentinoids [15,16]. Although mirogabalin is expected to provide superior clinical utility in suppressing cough hypersensitivity, empirical clinical evidence regarding its efficacy and safety in chronic cough remains scarce. Therefore, this retrospective study aimed to evaluate the clinical efficacy and safety of mirogabalin for subacute or chronic cough and to identify patient characteristics associated with favorable therapeutic responses.

## Material and Methods

### Study Design and Participants

This retrospective observational study was conducted at the Department of Respiratory Medicine, Toyama Prefectural Central Hospital (Toyama, Japan). We reviewed adult patients (≥ 18 years of age) who were newly prescribed mirogabalin for its antitussive effect between April 2019 and June 2023. Eligible patients were those presenting with subacute or chronic cough, defined as a primary clinical symptom of cough persisting for 4 weeks or longer. Patients were excluded if their cough was strongly suspected to be attributable to active pulmonary infections, tuberculosis, or thoracic malignancy, or if mirogabalin was prescribed for non-respiratory indications (e.g., peripheral neuropathic pain) where cough was not the primary treatment target.

### Treatment Protocol

Mirogabalin was administered as part of routine clinical practice. Dosage, titration schedule, treatment duration, concomitant medications, and discontinuation criteria were determined at the discretion of the treating physician. Mirogabalin was typically initiated at 2.5 or 5 mg twice daily (5–10 mg/day) and titrated up to 10 mg twice daily (20 mg/day) or 15 mg twice daily (30 mg/day) based on clinical response and tolerability, with appropriate dosage adjustments for renal function in accordance with the Japanese package insert.

### Data Collection

Patient demographics, clinical characteristics, and laboratory data were retrospectively extracted from electronic and paper medical records:

- **Baseline Demographics**: Age, sex, smoking history (never vs. former smoker, cumulative pack-years), duration of cough (<1 year, 1–3 years, ≥ 3 years), cough characteristics (productive vs. dry, diurnal timing, postural/movement triggers), final clinical diagnoses, and comorbidities.
- **Physiological and Laboratory Findings**: Pulmonary function tests (including percent predicted forced expiratory volume in 1 second [FEV_1_% predicted]), fractional exhaled nitric oxide (F_E_NO), and peripheral blood biomarkers (white blood cell count, neutrophil count, eosinophil count, C-reactive protein [CRP], and total serum immunoglobulin E [IgE]).
- **Treatment Information**: Mirogabalin dosing (initial, maintenance, maximum), duration of treatment, reasons for discontinuation, and comprehensive history of non-mirogabalin antitussive or respiratory medications prescribed prior to or concomitantly with mirogabalin.
- **Safety Assessment**: Adverse events documented in the medical records throughout the treatment period.

### Outcome Assessment

The primary outcome was the best-achieved clinical antitussive response documented by the treating physician following mirogabalin initiation. Clinical efficacy was categorized into three predefined groups:

1. **Marked effect**: Almost complete resolution of cough, or marked symptomatic improvement judged by both patient and physician.
2. **Limited effect**: Partial symptomatic improvement with residual cough.
3. **Null effect**: No change or worsening of cough symptoms.

### Ethical Considerations

The study protocol was approved by the Clinical Research Ethics Committee of Toyama Prefectural Central Hospital (Approval No. 65-76). All patient data were fully anonymized prior to analysis. The requirement for written informed consent was waived due to the retrospective observational design, and an opt-out opportunity was provided via public disclosure on the hospital’s official website in accordance with the Ethical Guidelines for Medical and Biological Research Involving Human Subjects in Japan.

### Statistical Analysis

Continuous variables are expressed as median and interquartile range (IQR), and categorical variables are presented as number (*n*) and percentage (%). Comparisons among the three clinical response groups (Marked, Limited, and Null) were conducted using Fisher’s exact test for categorical variables and one-way analysis of variance (ANOVA) for continuous variables. When significant overall differences were identified by ANOVA, Tukey’s Honestly Significant Difference (HSD) test was performed for post-hoc multiple pairwise comparisons. A two-sided *p*-value < 0.05 was considered statistically significant. All statistical analyses were conducted using R version 4.5.0 (R Foundation for Statistical Computing, Vienna, Austria).

## Results

### Patient Characteristics and Baseline Demographics

A total of 57 patients were included in the study cohort. The clinical response to mirogabalin was classified as a Marked effect in 26 patients (45.6%), a Limited effect in 10 patients (17.5%), and a Null effect in 21 patients (36.8%) (**Table 1**).

**Table 1.** Baseline Demographic and Clinical Characteristics Stratified by Clinical Response to Mirogabalin.

| **Characteristic** | **Total<br>(N = 57)** | **Marked Effect<br>(n = 26)** | **Limited Effect<br>(n = 10)** | **Null Effect<br>(n = 21)** | ***P* value<sup>†</sup>** |
|---|---|---|---|---|---|
| **Participants, n (%)** | 57 (100.0%) | 26 (45.6%) | 10 (17.5%) | 21 (36.8%) | — |
| **Age (years)<br>median (IQR)** | 62.0 (43.0–73.0) | 56.5 (41.5–72.0) | 61.0 (50.2–70.5) | 64.0 (46.0–74.0) | 0.832 |
| **Sex (Female / Male), n** | 35 / 22 | 19 / 7 | 6 / 4 | 10 / 11 | 0.1864 |
| **Primary Diagnosis, n (%)** |  |  |  |  | 0.1354 |
| Unexplained Chronic Cough (UCC) | 22 (38.6%) | 12 (54.5%) | 4 (18.2%) | 6 (27.3%) |  |
| Post-infectious Cough | 10 (17.5%) | 7 (70.0%) | 0 (0.0%) | 3 (30.0%) |  |
| Cough Hyperreactivity | 8 (14.0%) | 4 (50.0%) | 1 (12.5%) | 3 (37.5%) |  |
| Interstitial Lung Disease | 4 (7.0%) | 0 (0.0%) | 1 (25.0%) | 3 (75.0%) |  |
| Eosinophilic Bronchitis | 2 (3.5%) | 0 (0.0%) | 2 (100.0%) | 0 (0.0%) |  |
| Non-tuberculous Mycobacterial Infection | 2 (3.5%) | 0 (0.0%) | 2 (100.0%) | 0 (0.0%) |  |
| Psychogenic Cough | 2 (3.5%) | 0 (0.0%) | 0 (0.0%) | 2 (100.0%) |  |
| Subacute Cough | 2 (3.5%) | 0 (0.0%) | 0 (0.0%) | 2 (100.0%) |  |
| Bronchiolitis Obliterans | 1 (1.8%) | 0 (0.0%) | 0 (0.0%) | 1 (100.0%) |  |
| Organizing Pneumonia | 1 (1.8%) | 1 (100.0%) | 0 (0.0%) | 0 (0.0%) |  |
| Upper Airway Cough Syndrome (UACS) | 1 (1.8%) | 1 (100.0%) | 0 (0.0%) | 0 (0.0%) |  |
| Psychogenic Asthma | 1 (1.8%) | 1 (100.0%) | 0 (0.0%) | 0 (0.0%) |  |
| Pulmonary Sarcoidosis | 1 (1.8%) | 0 (0.0%) | 0 (0.0%) | 1 (100.0%) |  |
| **Smoking History** |  |  |  |  |  |
| Never / Ex-smoker, n | 38 / 19 | 19 / 7 | 6 / 4 | 13 / 8 | 0.2767 |
| Pack-years<br>median (IQR) | 0.0 (0.0–6.6) | 0.0 (0.0–1.88) | 0.0 (0.0–12.5) | 0.0 (0.0–16.5) | 0.1535 |
| **Cough Duration (years), n (%)** |  |  |  |  | **0.0318**<sup>\*</sup> |
| < 1 year | 40 (70.2%) | 22 (55.0%) | 5 (12.5%) | 13 (32.5%) |  |
| 1–3 years | 3 (5.3%) | 1 (33.3%) | 2 (66.7%) | 0 (0.0%) |  |
| ≥ 3 years | 14 (24.6%) | 3 (21.4%) | 3 (21.4%) | 8 (57.1%) |  |
| **Cough Timing & Characteristics, n (%)** |  |  |  |  |  |
| Productive cough | 15 (26.3%) | 6 (40.0%) | 4 (26.7%) | 5 (33.3%) | 0.6161 |
| Morning | 11 (19.3%) | 7 (63.6%) | 2 (18.2%) | 2 (18.2%) | 0.3326 |
| Evening to night | 14 (24.6%) | 8 (57.1%) | 2 (14.3%) | 4 (28.6%) | 0.6585 |
| All day | 35 (61.4%) | 14 (40.0%) | 7 (20.0%) | 14 (40.0%) | 0.6273 |
| With movement / exertion | 3 (5.3%) | 1 (33.3%) | 1 (33.3%) | 1 (33.3%) | 1.000 |
| **Physiological & Laboratory Findings** |  |  |  |  |  |
| FEV<sub>1</sub>, % predicted (n = 43)<br>median (IQR) | 92.5 (77.6–105.6) | 98.0 (89.6–110.3) | 80.1 (72.7–91.8) | 82.8 (70.6–103.8) | **0.0442**<sup>\*</sup> |
| Neutrophil count (/μL)<br>median (IQR) | 4508 (3238–5581) | 3669 (2369–4068) | 5523 (4990–7179) | 4635 (3888–6573) | **< 0.0001**<sup>\*\*\*</sup> |
| Eosinophil count (/μL)<br>median (IQR) | 130 (56–203) | 131 (73–162) | 143 (14–173) | 109 (59–212) | 0.307 |
| C-reactive protein (mg/dL)<br>median (IQR) | 0.19 (0.04–0.66) | 0.12 (0.02–0.59) | 0.40 (0.14–1.34) | 0.19 (0.04–0.60) | 0.250 |
| Total IgE (IU/mL, n = 35)<br>median (IQR) | 67.0 (20.5–218.5) | 67.0 (19.0–174.0) | 25.0 (22.0–94.0) | 83.0 (26.0–420.0) | 0.452 |
| F<sub>E</sub>NO (ppb, n = 31)<br>median (IQR) | 15.5 (10.8–32.8) | 18.0 (10.0–31.0) | 13.0 (12.5–15.5) | 17.5 (11.0–38.5) | 0.685 |
| **Prescription Dosage of Mirogabalin** |  |  |  |  |  |
| Maintenance dose (mg/day)<br>median (IQR) | 20 (10–20) | 20 (10–20) | 15 (10–20) | 10 (10–20) | 0.171 |

*Note*: Data are presented as median (IQR) or n (%). <sup>†</sup>*P* values were calculated using Fisher’s exact test for categorical variables and one-way ANOVA or Kruskal-Wallis test for continuous variables. <sup>\*</sup>*P* < 0.05, <sup>\*\*\*</sup>*P* < 0.001.
*Abbreviations*: FEV<sub>1</sub>, forced expiratory volume in 1 second; F<sub>E</sub>NO, fractional exhaled nitric oxide; IgE, immunoglobulin E; IQR, interquartile range; UCC, unexplained chronic cough.

The median age of the overall cohort was 62.0 years (IQR, 43.0–73.0), with no significant difference among the three response groups (Marked: 56.5 years [IQR, 41.5–72.0]; Limited: 61.0 years [IQR, 50.2–70.5]; Null: 64.0 years [IQR, 46.0–74.0]; *p* = 0.832). Females predominated the cohort (35 females, 61.4%; 22 males, 38.6%), with no significant sex difference across groups (*p* = 0.1864).

### Primary Diagnoses and Cough Duration

The 57 patients were categorized into 13 primary diagnoses (**Table 1**). The three most frequent diagnoses were unexplained chronic cough (UCC, *n* = 22, 38.6%), post-infectious cough (*n* = 10, 17.5%), and cough hyperreactivity (*n* = 8, 14.0%), collectively accounting for 70.2% of the cohort. A Marked response was achieved in >50% of patients within each of these major diagnostic categories: 70.0% (7/10) in post-infectious cough, 54.5% (12/22) in UCC, and 50.0% (4/8) in cough hyperreactivity. The distribution of treatment efficacy did not differ significantly by primary diagnosis (*p* = 0.1354).

Smoking status (never vs. former smoker; *p* = 0.2767) and cumulative smoking exposure (overall median 0.0 pack-years, IQR 0.0–6.6; *p* = 0.1535) showed no significant association with treatment efficacy.

Stratification by cough duration revealed a statistically significant association with treatment response (*p* = 0.0318). Patients with a cough duration of <1 year exhibited a Marked response rate of 55.0% (22/40), compared with 33.3% (1/3) in those with 1–3 years and 21.4% (3/14) in those with ≥ 3 years of symptoms (**Table 1**). Cough characteristics (productive cough in 26.3%, diurnal timing, and movement triggers) showed no significant correlation with treatment outcomes.

### Physiological and Laboratory Findings

In pulmonary function testing (*n* = 43), the median FEV_1_% predicted for the overall cohort was 92.5% (IQR, 77.6–105.6%) (**Table 1**). Significant variation in FEV_1_% predicted was observed across the three groups (*p* = 0.0442). Patients in the Marked group had a higher median FEV_1_% predicted (98.0%, IQR 89.6–110.3%) than those in the Limited (80.1%, IQR 72.7–91.8%) and Null groups (82.8%, IQR 70.6–103.8%) (**Figure 1A**), although pairwise post-hoc comparisons showed borderline differences (Marked vs. Limited: *p* = 0.161; Marked vs. Null: *p* = 0.0625). F_E_NO levels (*n* = 31) showed no significant differences among groups (overall median 15.5 ppb, IQR 10.8–32.8; *p* = 0.685).

**Figure 1.**
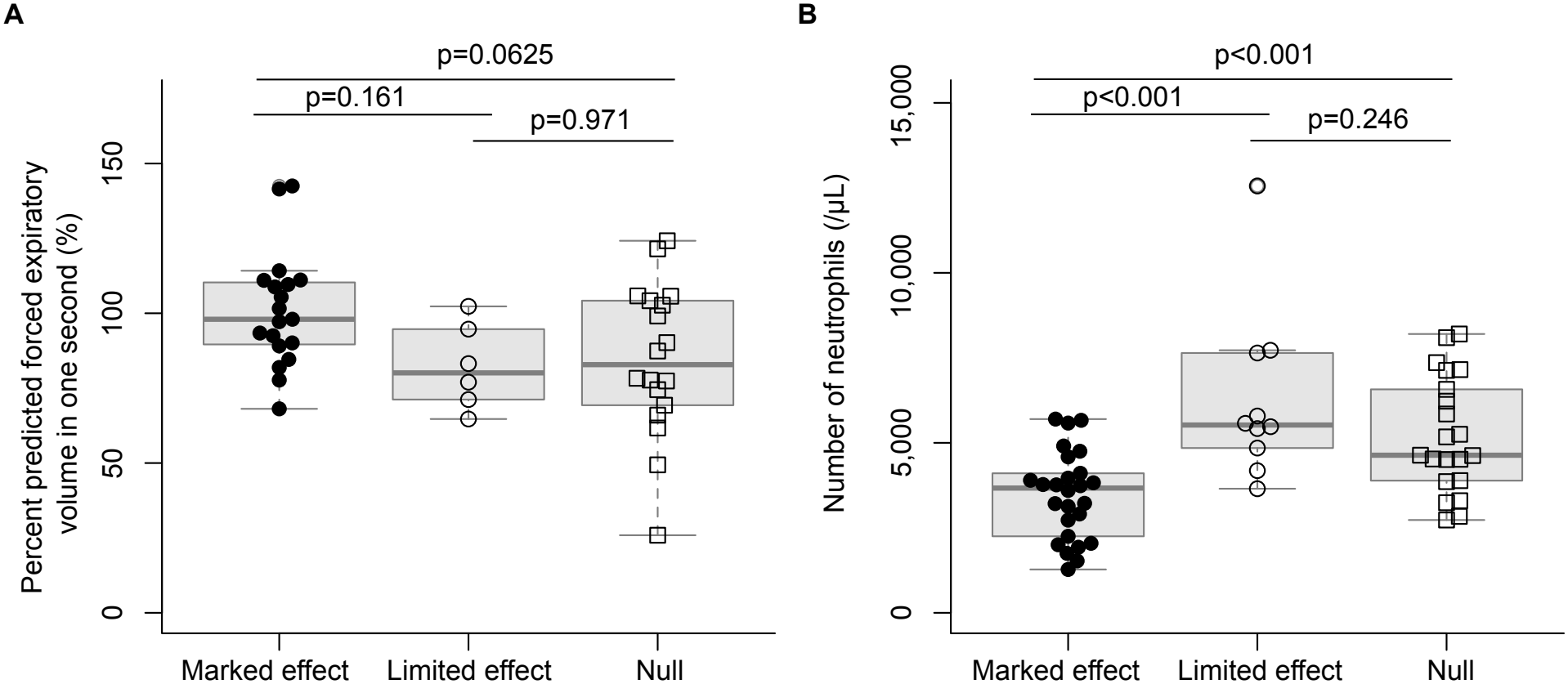
Comparison of baseline FEV_1_% predicted and peripheral blood neutrophil counts among mirogabalin response groups. Beeswarm plots illustrating the distribution of (A) percent predicted forced expiratory volume in 1 second (FEV_1_% predicted) and (B) peripheral blood neutrophil counts (/μL) in patients stratified by clinical response to mirogabalin (Marked effect, Limited effect, and Null effect). Horizontal bars indicate median values for each group. Overall group differences were analyzed by one-way analysis of variance (ANOVA), followed by Tukey’s Honestly Significant Difference (HSD) test for post-hoc multiple pairwise comparisons. FEV_1_% predicted was significantly higher in the Marked group compared with the Limited and Null groups (*p* = 0.0442), and peripheral neutrophil counts were significantly lower in the Marked group compared with both the Limited (*p* < 0.001) and Null groups (*p* < 0.001).

In hematological assessments, peripheral blood neutrophil counts differed significantly among the three clinical response groups (*p* < 0.0001) (**Table 1**). The median neutrophil count was significantly lower in the Marked group (3,669/μL, IQR 2,369–4,068; overall median 4,508/μL, IQR 3,238–5,581) compared with both the Limited group (5,523/μL, IQR 4,990–7,179; post-hoc *p* < 0.001) and the Null group (4,635/μL, IQR 3,888–6,573; post-hoc *p* < 0.001) (**Figure 1B**). Peripheral blood eosinophil counts (*p* = 0.307), serum CRP (*p* = 0.250), and total serum IgE levels (*n* = 35, *p* = 0.452) showed no significant differences among groups.

The median maintenance dosage of mirogabalin was 20 mg/day (IQR, 10–20) overall (Marked: 20 [IQR, 10– 20]; Limited: 15 [IQR, 10–20]; Null: 10 [IQR, 10–20] mg/day), with no significant difference among response categories (*p* = 0.171).

### Previous Medication History and Efficacy Associations

The 57 patients had been treated with a wide variety of non-mirogabalin medications prior to or concomitantly with mirogabalin, encompassing 14 distinct drug classes (**Table 2**). The overall median number of non-mirogabalin medications prescribed per patient was 6.0 (IQR, 5.0–8.0). The number of prior medications was significantly lower in the Marked group (median 5.5, IQR 4.25–7.0) compared with the Null group (median 7.0, IQR 6.0–8.0; overall *p* = 0.0384).

**Table 2.** Therapeutic Efficacy of Mirogabalin in Relation to Previous and Concomitant Medications.

| **Medication Class /<br>Response to Prior Treatment** | **Total Treated, n<br>(% of 57)** | **Marked Effect<br>(n = 26)** | **Limited Effect<br>(n = 10)** | **Null Effect<br>(n = 21)** | ***P* value<sup>†</sup>** |
|---|---|---|---|---|---|
| **All Participants** | 57 (100.0%) | 26 (45.6%) | 10 (17.5%) | 21 (36.8%) | — |
| **Number of non-mirogabalin medications**<br>median (IQR) | 6.0 (5.0–8.0) | 5.5 (4.25–7.0) | 6.0 (5.0–7.0) | 7.0 (6.0–8.0) | **0.0384**<sup>\*</sup> |
| **Inhaled Corticosteroids (ICS)** | 47 (82.5%) | 22 (46.8%) | 7 (14.9%) | 18 (38.3%) | 0.2468 |
| Null response | 32 (68.1%) | 17 (53.1%) | 3 (9.4%) | 12 (37.5%) |  |
| Limited response | 15 (31.9%) | 5 (33.3%) | 4 (26.7%) | 6 (40.0%) |  |
| Marked response | 0 (0.0%) | 0 (0.0%) | 0 (0.0%) | 0 (0.0%) |  |
| **Oral Corticosteroids (OCS)** | 16 (28.1%) | 6 (37.5%) | 2 (12.5%) | 8 (50.0%) | 0.5385 |
| Null response | 12 (75.0%) | 4 (33.3%) | 1 (8.3%) | 7 (58.3%) |  |
| Limited response | 2 (12.5%) | 1 (50.0%) | 1 (50.0%) | 0 (0.0%) |  |
| Marked response | 2 (12.5%) | 1 (50.0%) | 0 (0.0%) | 1 (50.0%) |  |
| **H<sub>1</sub>-Antihistamines** | 53 (93.0%) | 24 (45.3%) | 9 (17.0%) | 20 (37.7%) | **0.0377**<sup>\*</sup> |
| Null response | 39 (73.6%) | 21 (53.8%) | 4 (10.3%) | 14 (35.9%) |  |
| Limited response | 14 (26.4%) | 3 (21.4%) | 5 (35.7%) | 6 (42.9%) |  |
| Marked response | 0 (0.0%) | 0 (0.0%) | 0 (0.0%) | 0 (0.0%) |  |
| **Leukotriene Receptor Antagonists (LTRA)** | 47 (82.5%) | 22 (46.8%) | 9 (19.1%) | 16 (34.0%) | **0.0197**<sup>\*</sup> |
| Null response | 35 (74.5%) | 20 (57.1%) | 4 (11.4%) | 11 (31.4%) |  |
| Limited response | 12 (25.5%) | 2 (16.7%) | 5 (41.7%) | 5 (41.7%) |  |
| Marked response | 0 (0.0%) | 0 (0.0%) | 0 (0.0%) | 0 (0.0%) |  |
| **Long-Acting β<sub>2</sub>-Agonists (LABA)** | 47 (82.5%) | 20 (42.6%) | 9 (19.1%) | 18 (38.3%) | 0.0561 |
| Null response | 34 (72.3%) | 18 (52.9%) | 5 (14.7%) | 11 (32.4%) |  |
| Limited response | 13 (27.7%) | 2 (15.4%) | 4 (30.8%) | 7 (53.8%) |  |
| Marked response | 0 (0.0%) | 0 (0.0%) | 0 (0.0%) | 0 (0.0%) |  |
| **Long-Acting Muscarinic Antagonists (LAMA)** | 33 (57.9%) | 13 (39.4%) | 7 (21.2%) | 13 (39.4%) | 0.0577 |
| Null response | 23 (69.7%) | 12 (52.2%) | 3 (13.0%) | 8 (34.8%) |  |
| Limited response | 10 (30.3%) | 1 (10.0%) | 4 (40.0%) | 5 (50.0%) |  |
| Marked response | 0 (0.0%) | 0 (0.0%) | 0 (0.0%) | 0 (0.0%) |  |
| **Antibiotics** | 23 (40.4%) | 9 (39.1%) | 5 (21.7%) | 9 (39.1%) | 0.3953 |
| Null response | 21 (91.3%) | 9 (42.9%) | 4 (19.0%) | 8 (38.1%) |  |
| Limited response | 1 (4.3%) | 0 (0.0%) | 1 (100.0%) | 0 (0.0%) |  |
| Marked response | 1 (4.3%) | 0 (0.0%) | 0 (0.0%) | 1 (100.0%) |  |
| **Macrolides** | 21 (36.8%) | 6 (28.6%) | 5 (23.8%) | 10 (47.6%) | 0.5714 |
| Null response | 18 (85.7%) | 6 (33.3%) | 4 (22.2%) | 8 (44.4%) |  |
| Limited response | 3 (14.3%) | 0 (0.0%) | 1 (33.3%) | 2 (66.7%) |  |
| Marked response | 0 (0.0%) | 0 (0.0%) | 0 (0.0%) | 0 (0.0%) |  |
| **Codeine** | 9 (15.8%) | 1 (11.1%) | 1 (11.1%) | 7 (77.8%) | 0.2222 |
| Null response | 8 (88.9%) | 1 (12.5%) | 0 (0.0%) | 7 (87.5%) |  |
| Limited response | 1 (11.1%) | 0 (0.0%) | 1 (100.0%) | 0 (0.0%) |  |
| Marked response | 0 (0.0%) | 0 (0.0%) | 0 (0.0%) | 0 (0.0%) |  |
| **PPI / P-CAB** | 23 (40.4%) | 9 (39.1%) | 3 (13.0%) | 11 (47.8%) | 0.8742 |
| Null response | 19 (82.6%) | 7 (36.8%) | 3 (15.8%) | 9 (47.4%) |  |
| Limited response | 3 (13.0%) | 1 (33.3%) | 0 (0.0%) | 2 (66.7%) |  |
| Marked response | 1 (4.3%) | 1 (100.0%) | 0 (0.0%) | 0 (0.0%) |  |
| **Herbal Medicine (Kampo)** | 24 (42.1%) | 10 (41.7%) | 4 (16.7%) | 10 (41.7%) | 0.3295 |
| Null response | 19 (79.2%) | 8 (42.1%) | 2 (10.5%) | 9 (47.4%) |  |
| Limited response | 5 (20.8%) | 2 (40.0%) | 2 (40.0%) | 1 (20.0%) |  |
| Marked response | 0 (0.0%) | 0 (0.0%) | 0 (0.0%) | 0 (0.0%) |  |
| **Psychotropic Medications** | 5 (8.8%) | 1 (20.0%) | 0 (0.0%) | 4 (80.0%) | 1.0000 |
| Null response | 4 (80.0%) | 1 (25.0%) | 0 (0.0%) | 3 (75.0%) |  |
| Limited response | 0 (0.0%) | 0 (0.0%) | 0 (0.0%) | 0 (0.0%) |  |
| Marked response | 1 (20.0%) | 0 (0.0%) | 0 (0.0%) | 1 (100.0%) |  |
| **Gefapixant** | 10 (17.5%) | 2 (20.0%) | 1 (10.0%) | 7 (70.0%) | 0.5333 |
| Null response | 8 (80.0%) | 1 (12.5%) | 1 (12.5%) | 6 (75.0%) |  |
| Limited response | 2 (20.0%) | 1 (50.0%) | 0 (0.0%) | 1 (50.0%) |  |
| Marked response | 0 (0.0%) | 0 (0.0%) | 0 (0.0%) | 0 (0.0%) |  |
| **Biologics** | 2 (3.5%) | 1 (50.0%) | 0 (0.0%) | 1 (50.0%) | 1.0000 |
| Null response | 1 (50.0%) | 1 (100.0%) | 0 (0.0%) | 0 (0.0%) |  |
| Limited response | 1 (50.0%) | 0 (0.0%) | 0 (0.0%) | 1 (100.0%) |  |
| Marked response | 0 (0.0%) | 0 (0.0%) | 0 (0.0%) | 0 (0.0%) |  |

*Note*: Data are presented as n (%) or median (IQR). Percentages in response columns represent row percentages (proportions within each medication and response category). <sup>†</sup>*P* values were calculated using Fisher’s exact test for categorical variables and one-way ANOVA for continuous variables. <sup>\*</sup>*P* < 0.05.
*Abbreviations*: H<sub>1</sub>, histamine type 1; ICS, inhaled corticosteroids; IQR, interquartile range; LABA, long-acting β<sub>2</sub>-agonists; LAMA, long-acting muscarinic antagonists; LTRA, leukotriene receptor antagonists; OCS, oral corticosteroids; P-CAB, potassium-competitive acid blockers; PPI, proton pump inhibitors.

Most prior medications yielded low rates of symptomatic resolution. When examining the relationship between prior drug response and mirogabalin efficacy, patients who had failed prior H_1_-antihistamines demonstrated a significantly higher rate of Marked response to mirogabalin (21/39, 53.8%) compared with those who had achieved partial relief from H_1_-antihistamines (3/14, 21.4%; *p* = 0.0377). Similarly, patients with a Null response to prior leukotriene receptor antagonists (LTRA) exhibited a significantly higher Marked response rate to mirogabalin (20/35, 57.1%) compared with those with a Limited response (2/12, 16.7%; *p* = 0.0197). High rates of Marked response to mirogabalin were also observed among patients who failed prior LABA (18/34, 52.9%; *p* = 0.0561) and LAMA (12/23, 52.2%; *p* = 0.0577). Conversely, patients who received codeine or gefapixant showed high rates of Null response to mirogabalin (77.8% [7/9] and 70.0% [7/10], respectively).

### Comorbidities

Comorbidities were present in 37 of 57 patients (64.9%), spanning 21 clinical conditions (**Table 3**). The presence or absence of comorbidities did not significantly influence the therapeutic efficacy of mirogabalin (*p* = 0.4394). Among conditions with ≥ 4 cases, patients with comorbid bronchial asthma showed a high Marked response rate (83.3%, 5/6), whereas patients with interstitial lung disease exhibited a high proportion of Null responses (57.1%, 4/7).

**Table 3.** Clinical Response to Mirogabalin Stratified by Comorbidities.

| **Comorbidity<sup>a</sup>** | **Total Cases<br>(n)** | **Marked Effect<br>(n, %)** | **Limited Effect<br>(n, %)** | **Null Effect<br>(n, %)<sup>†</sup>** |
|---|---|---|---|---|
| **None** | 20 | 11 (55.0%) | 2 (10.0%) | 7 (35.0%) |
| Interstitial lung disease | 7 | 2 (28.6%) | 1 (14.3%) | 4 (57.1%) |
| Bronchial asthma | 6 | 5 (83.3%) | 0 (0.0%) | 1 (16.7%) |
| Nontuberculous mycobacterial infection | 4 | 1 (25.0%) | 2 (50.0%) | 1 (25.0%) |
| Cough variant asthma | 2 | 0 (0.0%) | 1 (50.0%) | 1 (50.0%) |
| Eosinophilic bronchitis | 2 | 2 (100.0%) | 0 (0.0%) | 0 (0.0%) |
| Ground-glass nodule (GGN) | 2 | 1 (50.0%) | 0 (0.0%) | 1 (50.0%) |
| Lung cancer | 2 | 0 (0.0%) | 0 (0.0%) | 2 (100.0%) |
| Mood disorder | 2 | 1 (50.0%) | 0 (0.0%) | 1 (50.0%) |
| Atelectasis | 1 | 0 (0.0%) | 1 (100.0%) | 0 (0.0%) |
| Bronchiolitis obliterans | 1 | 0 (0.0%) | 0 (0.0%) | 1 (100.0%) |
| Post-COVID-19 cough sequelae | 1 | 0 (0.0%) | 0 (0.0%) | 1 (100.0%) |
| Gastroesophageal reflux disease (GERD) | 1 | 1 (100.0%) | 0 (0.0%) | 0 (0.0%) |
| Laryngeal chondrosarcoma | 1 | 1 (100.0%) | 0 (0.0%) | 0 (0.0%) |
| Lymph node metastasis / cancer | 1 | 0 (0.0%) | 1 (100.0%) | 0 (0.0%) |
| Neurosis | 1 | 1 (100.0%) | 0 (0.0%) | 0 (0.0%) |
| Otitis media | 1 | 1 (100.0%) | 0 (0.0%) | 0 (0.0%) |
| Postnasal drip | 1 | 1 (100.0%) | 0 (0.0%) | 0 (0.0%) |
| Pulmonary sarcoidosis | 1 | 0 (0.0%) | 0 (0.0%) | 1 (100.0%) |
| Renal pelvic cancer | 1 | 0 (0.0%) | 1 (100.0%) | 0 (0.0%) |
| Sinusitis | 1 | 0 (0.0%) | 0 (0.0%) | 1 (100.0%) |

*Note*: Data are presented as n (%). Percentages in response columns represent row proportions.
<sup>a</sup> Some patients had multiple overlapping comorbidities.
<sup>†</sup> **NS (not significant)**: No statistically significant difference in overall response rate was found based on the presence or absence of comorbidities (*p* = 0.4394 by Fisher’s exact test).
*Abbreviations*: GERD, gastroesophageal reflux disease; GGN, ground-glass nodule.

### Safety and Tolerability

Adverse events occurred in 6 of 57 patients (10.5%) during mirogabalin treatment. No serious adverse events were observed. Reported adverse events comprised somnolence in 4 patients (7.0%), lower extremity paresthesia in 1 patient (1.8%), and increased appetite in 1 patient (1.8%). Drug discontinuation specifically attributed to an adverse event occurred in only 1 patient (due to increased appetite). In two other patients who experienced mild adverse events (somnolence and paresthesia), discontinuation was primarily driven by lack of clinical efficacy. All adverse events resolved completely upon drug cessation.

## Discussion

In this retrospective study of 57 patients with subacute or chronic cough treated in routine clinical practice, mirogabalin demonstrated notable antitussive efficacy, achieving a Marked clinical response in 45.6% of patients. Favorable responses were significantly associated with shorter cough duration (<1 year), lower baseline peripheral blood neutrophil counts, and resistance to prior conventional therapies such as H_1_-antihistamines and LTRAs. Furthermore, mirogabalin was effective at low-to-moderate daily doses (median 20 mg/day; IQR, 10–20 mg/day) and demonstrated high tolerability, with an adverse event incidence of only 10.5% and no serious complications. These findings provide initial clinical evidence supporting mirogabalin as a promising therapeutic option for refractory and unexplained cough.

### Neurobiological Mechanisms and Clinical Positioning

Chronic cough in the absence of active structural or infective pulmonary disease is increasingly recognized as cough hypersensitivity syndrome (CHS), driven by neuroplastic remodeling and central/peripheral sensory hypersensitivity [8]. For RCC and UCC, various targeted therapies—including centrally acting neuromodulators and peripheral P2X3 receptor antagonists such as gefapixant [18]—have been investigated. Conventional gabapentinoids (gabapentin and pregabalin) modulate voltage-gated calcium channels at the α_2_δ subunit, attenuating presynaptic calcium influx and subsequent neurotransmitter release in cough reflex pathways [8-11]. However, their real-world application is substantially constrained by dose-limiting central nervous system toxicities, with systematic reviews reporting high rates of dizziness, somnolence, and treatment discontinuation [8,19].

Mirogabalin possesses distinct pharmacological characteristics, including high binding affinity and slow dissociation kinetics specifically for the α_2_δ-1 and α_2_δ-2 subunits [15,16]. This profile affords sustained therapeutic efficacy with lower peak-to-trough fluctuations, translating to superior tolerability. In the present cohort, somnolence occurred in only 7.0% of patients, and discontinuation due to adverse events was required in only 1.8% (1/57), which compares favorably with published trials of gabapentin (discontinuation rates up to 15–20%) [9] and pregabalin [10]. Furthermore, clinical efficacy was attained at a median maintenance dose of 20 mg/day (IQR, 10–20 mg/day)—lower than the maximum approved neuropathic pain dose of 30 mg/day—suggesting that cough reflex hypersensitivity can be effectively suppressed within a low-to-moderate dosing range.

### Predictors of Mirogabalin Efficacy: Treatable Traits

Modern cough guidelines emphasize a “treatable traits” paradigm [17], identifying specific phenotypic markers that predict treatment responsiveness. In our analysis, two key clinical factors were significantly associated with mirogabalin efficacy:

First, shorter symptom duration (<1 year) was associated with a 55.0% Marked response rate, whereas duration >3 years yielded only 21.4% Marked response (*p* = 0.0318). This gradient suggests that long-standing cough may induce irreversible central neuroplasticity, synaptic reorganization, or structural airway remodeling that becomes increasingly refractory to pharmacologic neuromodulation [8]. Early intervention with neuromodulators before central sensitization becomes entrenched may optimize clinical outcomes.

Second, lower baseline peripheral blood neutrophil counts were strongly associated with a Marked response (*p* < 0.001). Patients with elevated neutrophil counts may harbor occult, non-eosinophilic, neutrophil-driven airway inflammation (e.g., subtle post-infectious bronchial inflammation or environmental exposure) that perpetuates mechanical cough stimulation. In contrast, patients with normal neutrophil counts and preserved FEV_1_ are more likely to have pure sensory neural hypersensitivity, representing the ideal target population for neuromodulatory therapy.

Additionally, patients who failed prior trials of H_1_-antihistamines (*p* = 0.0377) and LTRAs (*p* = 0.0197) exhibited higher rates of Marked response to mirogabalin. This finding suggests that once allergic, histamine-mediated, or leukotriene-mediated upper and lower airway inflammation has been ruled out by ineffective therapeutic trials, the underlying pathology is predominantly neurogenic CHS, which responds selectively to α_2_δ ligands.

### Study Limitations

Several limitations must be acknowledged. First, this was a single-center retrospective observational study with a relatively small sample size (*N* = 57), which limits statistical power for granular subgroup comparisons. Second, validated objective cough frequency monitors or standardized patient-reported outcome measures, such as the Leicester Cough Questionnaire (LCQ) or Cough Quality of Life Questionnaire (CQLQ), were not utilized in routine practice; clinical response was assessed through documented physician and patient evaluations. Third, because treatment allocation was not randomized or placebo-controlled, non-specific placebo effects and the natural resolution of subacute cough cannot be completely excluded, although the majority of patients had failed multiple prior medications (median 6.0 types). Prospective, randomized, placebo-controlled trials incorporating validated objective endpoints are warranted to confirm these findings.

## Conclusions

Mirogabalin demonstrated favorable clinical antitussive efficacy and excellent tolerability in patients with subacute or refractory chronic cough. Shorter cough duration and lower baseline peripheral neutrophil counts were identified as potential clinical predictors of favorable treatment response. Mirogabalin represents a promising therapeutic alternative for patients suffering from cough hypersensitivity syndrome who are refractory to conventional therapies.

## Data Availability

All data produced in the present study are available upon reasonable request to the authors.

## Declarations

### Ethics Approval and Consent to Participate

The study was conducted in accordance with the Declaration of Helsinki and approved by the Clinical Research Ethics Committee of Toyama Prefectural Central Hospital (Approval No. 65-76). The requirement for individual written informed consent was waived due to the retrospective observational design. An opt-out document was made publicly available on the hospital website.

### Consent for Publication

Not applicable.

### Availability of Data and Materials

The datasets analyzed during the current study are available from the corresponding author upon reasonable request.

### Authors’ Contributions

HT conceived and designed the study. HT and TI collected and curated clinical data. HT and TI performed statistical analyses. HT and TI drafted and revised the manuscript. All authors read and approved the final manuscript.

## Acknowledgements

The authors express their gratitude to the patients whose clinical data contributed to this research.

